# Feasibility, ease of use and patient acceptance of Bluetooth-enabled applications for remote monitoring of patients wearing implantable cardioverter defibrillators. Results of the REACTION observational registry

**DOI:** 10.64898/2026.12.02.26369536

**Authors:** A. Rapacciuolo, L. Álvarez-Acosta, A. Rossillo, L. Santini, D. Gianfrancesco, R. Di Rosa, E. Stabile, G. Basirico, A. Ruiz Duthil, M. Scarano, A. Monteiro, G. Leventopoulos, R. Rordorf

## Abstract

**Background:** Remote Monitoring (RM) systems were introduced in the early 2000s to enable remote follow-up of patients with cardiac implantable electronic devices (CIEDs). Initially, data transmission relied on radiofrequency transmitters connected to the device. More recently, Bluetooth technology and smartphone applications have enabled direct communication between CIEDs and patients’ mobile phones, eliminating the need for dedicated transmitters and facilitating timely transfer of clinically relevant data.

**Aim:** To evaluate patient compliance with and acceptance of Bluetooth-enabled smartphone applications for CIED remote monitoring.

**Methods:** The REACTION Registry is a nonprofit, international, multicenter, prospective observational study conducted in Italy, Spain, Portugal, and Greece. Device connectivity data were collected to assess the feasibility of smartphone-based RM. Patient acceptance was evaluated using REMASQ, a 12-item questionnaire assessing satisfaction with remote monitoring, ease of use, relationship with the healthcare team, psychological impact, perceived health benefits, and overall experience. Each item is scored on a five-point scale (0-4).

**Results:** A total of 257 patients (17% women; mean age 69 ± 10 years) were enrolled at 21 cardiology centers. Successful pairing of the CIED with the smartphone application and completion of the first data transmission were achieved in all patients. Overall, 206 patients (80%) connected the device to the RM system independently, while 51 required support from hospital staff, caregivers, or technical support. In addition, 217 patients (84%) performed device transmissions without assistance. REMASQ responses at follow-up showed high levels of acceptance and satisfaction with smartphone-based remote monitoring.

**Conclusion:** In this real-world multicenter registry, most patients successfully connected their CIEDs to a smartphone-based RM system and performed data transmissions independently. These findings support the feasibility of Bluetooth-enabled remote monitoring and demonstrate high patient acceptance of this approach.

## INTRODUCTION

The implantable cardioverter-defibrillator (ICD) is an established therapy for patients at risk of sudden cardiac death. [1] The first Remote Monitoring (RM) systems, introduced in the early 2000s, enabled clinicians to follow ICD patients remotely by automatically transmitting data from the patient’s home to the hospital. These systems provide information on battery status, lead impedance, sensing and capture thresholds, delivered therapies, and clinical alerts, potentially reducing the need for in-clinic follow-ups. [2] Some RM platforms also include tools for monitoring heart failure symptoms (e.g., edema or dyspnea), allowing early detection of worsening heart failure and preventing hospitalizations. [3] Multiple studies [4–7] have demonstrated that RM is safe and effective, facilitates early detection of silent but clinically significant events, and is associated with healthcare cost savings.

Recently, Bluetooth technology has enabled direct connectivity between cardiac implantable electronic devices (CIEDs) and patients’ smartphones, allowing automatic transmission of diagnostic data to physicians. Initial testing in patients with implantable cardiac monitors showed excellent usability and high patient acceptance. [8–9] The same technology has now been integrated into new generation ICDs.

The REACTION Registry aimed to evaluate the safety, efficacy, clinical value, and patient acceptance of Bluetooth-enabled remote monitoring in routine clinical practice ICD patients.

## TECHNOLOGY

Abbott (Sylmar, CA, USA) Bluetooth Low Energy (BLE) technology uses a free, downloadable device application, MyMerlinPulse^TM^ (hereafter referred to as “the app”) to enable secure transfer of information from the patient’s implantable device to a cloud-based repository for CIED data. Pairing between the CIED and the app can be performed at the hospital and requires only the patient’s smartphone. The CIED communicates directly with the smart device via BLE signals, eliminating the need for any external reader or bedside monitor.

The smartphone acts as a gateway, transmitting data to the network through cellular or Wi-Fi connectivity. BLE allows the app to automatically and securely communicate with the implantable device, with all data encrypted using National Institute of Standards and Technology (NIST) standard protocols.

The app provides patients with several features, including viewing the status and history of remote monitoring transmissions, tracking physical activity, and transferring arrhythmic episodes and diagnostic information. Additionally, it offers access to educational resources, a record of past transmissions, and a calendar of scheduled follow-ups. The app is available for both Android and iOS platforms.

## STUDY DESIGN

The REACTION Registry (NCT05175937, clinicaltrials.gov) was a non-profit, international, multicenter, prospective observational study.

The study design has been previously published. [16] The main study objectives were to evaluate feasibility of use of the Bluetooth technology and smartphone RM app and to assess patient adoption and acceptance of the app. The study was sponsored by the Department of Advanced Biomedical Sciences at Federico II University of Naples in Italy. The registry was conducted across 21 cardiology centers in Italy, Spain, Portugal, and Greece. Patients were monitored both in-clinic and remotely for one year after ICD implantation.

## STUDY POPULATION

The patients were screened to ensure they met all of the inclusion criteria and none of the exclusion criteria prior to study enrolment. In particular the inclusion criteria were: 1) indications for ICD implantation according to International Guidelines [1], 2) over 18 years of age, 3) ability to provide informed consent for registry participation and be willing and able to comply with the protocol described evaluations. Main exclusion criteria were: 1) unavailability to perform follow-up on site and 2) pregnancy.

## STUDY CONDUCT

The study was conducted according to ISO-14155 standards, good clinical practices, in accordance with the Declaration of Helsinki and the laws and regulations in the participating sites countries. The study was approved by the Ethics Committee of the University of Naples Federico II, which served as the coordinating center’s Ethics Committee. In accordance with local regulatory requirements, each participating center obtained the appropriate authorization and/or approval from its local Ethics Committee or Institutional Review Board before patient enrollment, and each subject signed the study written informed consent. The sponsor ensured training of all study personnel involved in study procedures and collection of data. All devices used in this investigation were market released in the countries participating in the clinical study and used within the instruction for use. Case report form completion and handling was performed electronically using an electronic data management system. Data were stored in a secure, password-protected database.

## STUDY FLOW-CHART

Patients were considered enrolled in the study once they signed the study informed consent.

The sequence of enrollment, device implantation and planned study visits is illustrated in Figure 1. However, sites were also allowed to follow their standard of care for scheduling transmissions.

**Figure 1.**
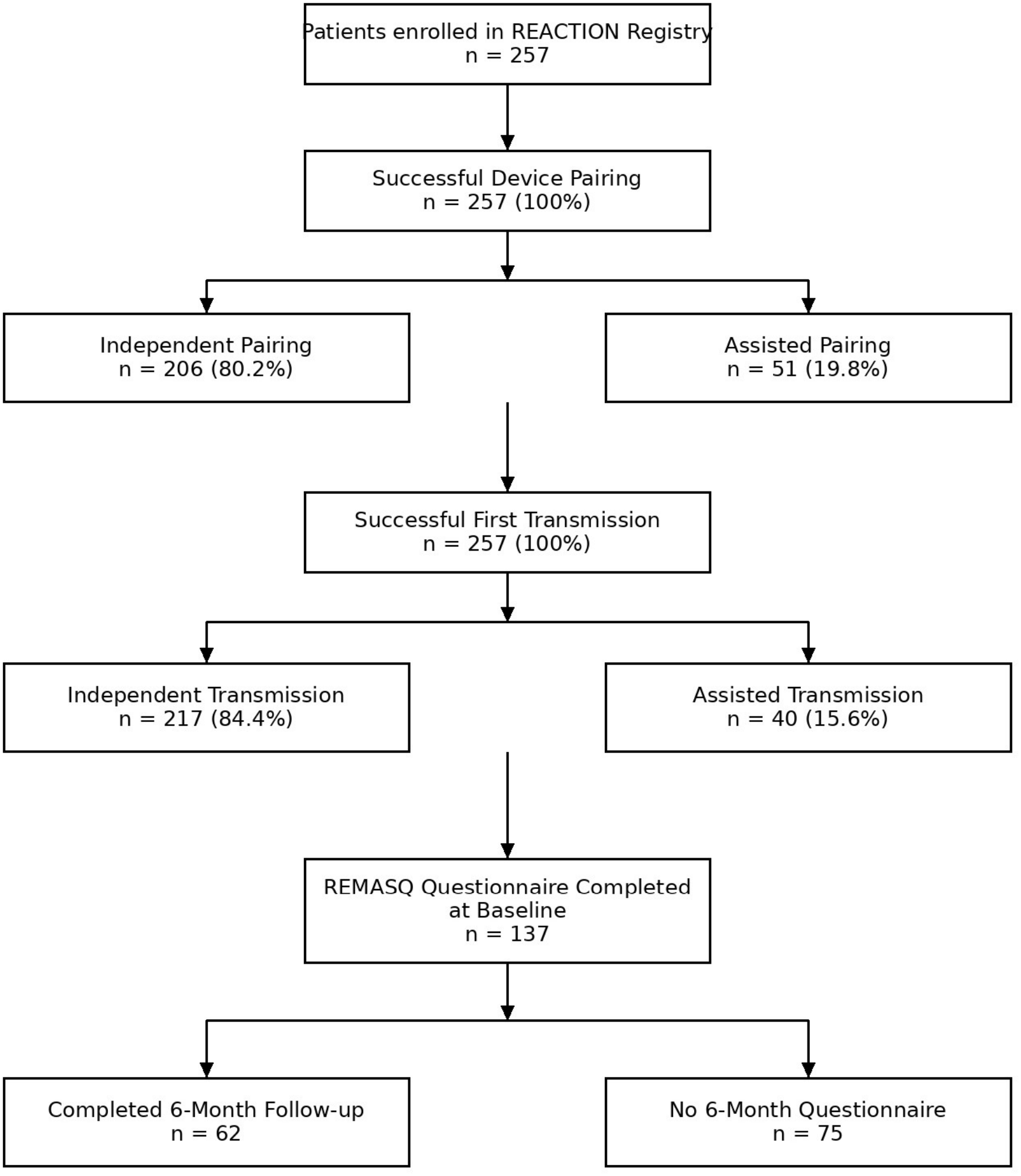
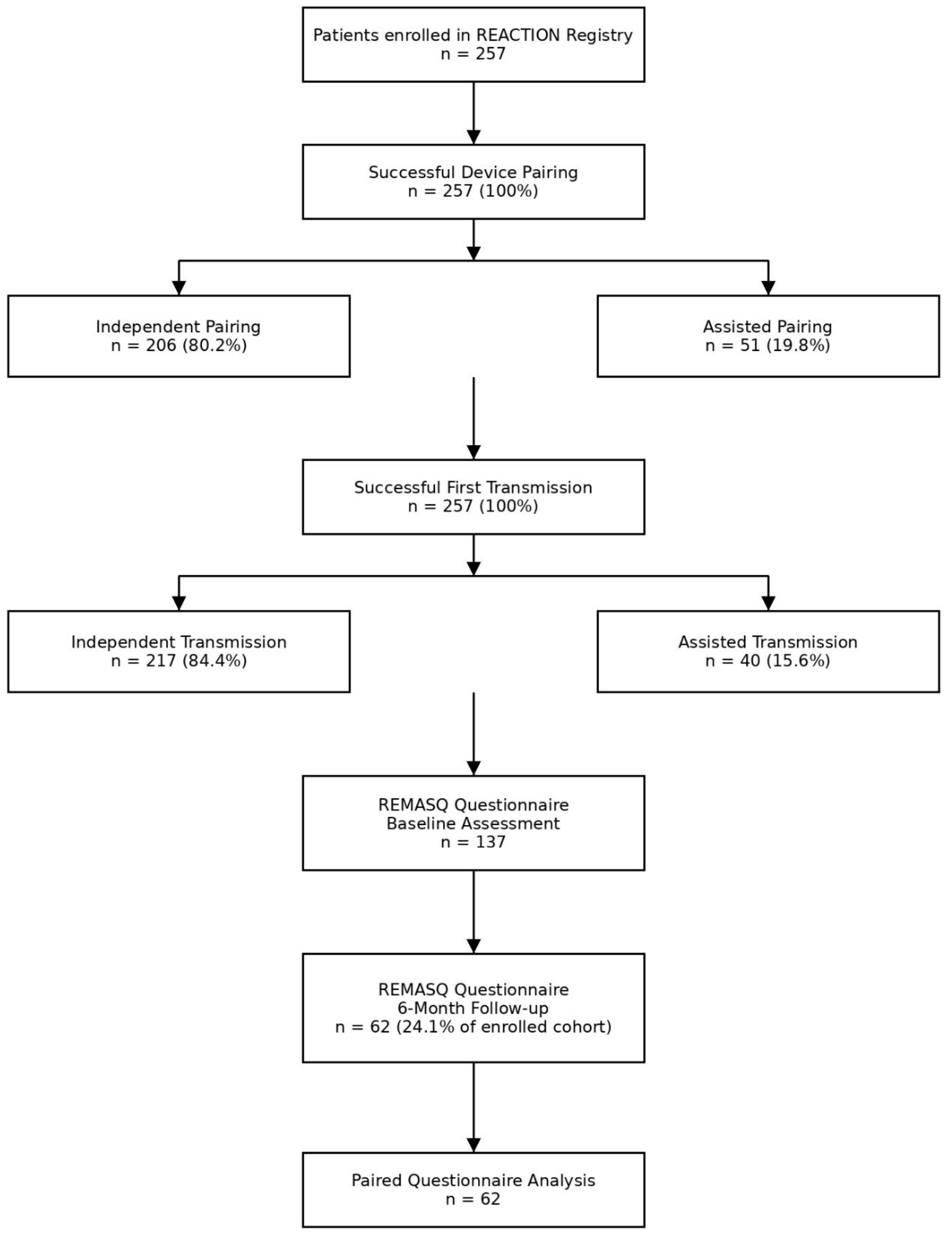
Study flow-chart and study outcomes. Device pairing and first transmission were successfully completed in all enrolled patients (n=257). Independent pairing was achieved in 206 patients (80.2%) and independent transmission in 217 patients (84.4%). REMASQ questionnaires were completed by 137 patients at baseline and by 62 patients at 6-month follow-up.

At the enrollment, 6 months and 12 months visits, patients completed the REMASQ (Remote Monitoring Acceptance and Satisfaction Questionnaire) [9]. Patients’ experience was measured in terms of perceived utility, assessment of ease of use, value of information, acceptance level and satisfaction. Overall satisfaction was considered positive for responses with a value ≥ 2.

Two negatively worded items of the questionnaire (“Is the app an inconvenience?” and “Did the app make you feel like you were being watched?”) were analyzed using the same coding scale as the other items; however, their interpretation was reversed. For these questions, a score <2 was considered indicative of a positive experience, whereas a score ≥2 reflected a negative perception.

## STUDY OBJECTIVES

The primary objective of the study was to evaluate feasibility of use of CIED remote monitoring with the smartphone App in terms of patient initial connectivity, acceptance, and satisfaction. In particular patient adherence was assessed by measuring the percentage of patients who registered in the RM system using the smartphone App .Patient acceptance and satisfaction was assessed using the REMASQ, a structured questionnaire consisting of 12 questions designed to explore multiple dimensions, including acceptance and satisfaction with remote monitoring, perceived relationship with the hospital, ease of technology use, psychological impact, health-related implications, and overall patient satisfaction. This questionnaire was previously tested to assess patients acceptance and satisfaction of remote monitoring Each question is scored on a five-point scale ranging from 0 to 4.

### STATISTICAL ANALYSIS

Statistical analyses were performed using Stata version 13.1 (StataCorp LLC, College Station, TX, USA).

Continuous variables are presented as mean ± standard deviation (SD) or median and interquartile range (IQR), as appropriate. Categorical variables are reported as frequencies and percentages The primary feasibility outcomes were successful device pairing, successful completion of the first transmission, independent device pairing, and independent transmission. For all key proportions, two-sided 95% confidence intervals (CIs) were calculated using the exact Clopper-Pearson method. Questionnaire responses were analyzed according to the REMASQ scoring system. Given the ordinal nature of the questionnaire items (5-point Likert scale) and the observed ceiling effect for several items, changes between baseline and follow-up assessments were evaluated using the Wilcoxon signed-rank test on paired observations only. For each questionnaire item, score distributions are reported together with descriptive statistics.

No imputation was performed for missing data. Analyses were conducted on available cases, and the number of observations included in each analysis is reported in the corresponding tables and figures.

Longitudinal questionnaire analyses were restricted to patients with both baseline and follow-up assessments available, and all comparisons were performed using paired data.

All statistical tests were two-sided, and a p-value <0.05 was considered statistically significant.

## Results

From September 2021, 21 sites enrolled a total of 257 consecutive patients in European countries:196 patients (76.3%) from Italy, 48 (18.7%) from Spain, 8 (3.1%) from Portugal, and 5 (1.9%) from Greece. The demographic characteristics of the enrolled population are reported in Table 1.

**Table 1.** Demographic characteristic of the enrolled patients.

|  | App (257) |
|---|---|
| Age | 69 ± 10 |
| Gender<br>Female<br>Male | 43 (17%)<br>214 (83%) |
| Device Type<br>CRT-D<br>ICD | 85 (33%)<br>172 (67%) |
| ICD Indication:<br>Primary prevention<br>Secondary prevention | 196 (76%)<br>61 (24%) |
| Smartphone<br>Patient’s Android<br>Patient’s Iphone<br>Provided by Manufacturer | 169 (66%)<br>17 (6%)<br>71 (28%) |
| NYHA<br>I<br>II<br>III<br>IV<br>Unknown | 18 (7%)<br>85 (33%)<br>16 (6%)<br>1 (1%)<br>118 (46%) |
| Hypertension | 162(63%) |
| Diabetes<br>Yes (not specified)<br>Type I<br>Type II<br>Uknown | 17 (6 %)<br>11 (4%)<br>70 (28%)<br>159 ( (62%) |
| Heart Failure | 175 (68%) |
| Cardiomyopathy<br>Ischaemic<br>Not Ischaemic<br>Unknown | 102 (40 %)<br>68 (26 %)<br>87 (34%) |
| History of ventricular arrhythmia | 66 (26%) |
| History of atrial arrhythmia | 44 (17%) |
| TIA | 13 (5%) |
| Stroke | 25 (10%) |

All enrolled patients fulfilled inclusion/exclusion criteria before participation; the denominator used for feasibility calculations (257 enrolled patients); the proportion of patients using their personal smartphone versus manufacturer-provided smartphones.

### Feasibility

The primary objective on adherence was successfully achieved: the pairing between the CIED and the app, followed by the first transmission, was achieved in all the 257 enrolled patients (100% (CI: 98,6%-100.0%).Among these, 206 patients (80%, CI (74,8% - 84,9%)) were able to connect the implanted device to the remote monitoring (RM) system independently. In the remaining 51 cases, RM connection was facilitated by hospital staff, caregivers, or the device manufacturer’s technical support team (SyncUp) (Table 2). Furthermore, 217 patients (84% (CI 79.4%-88.6%)) successfully performed device data transmissions on their own. This support was routinely provided by participating centers as part of standard clinical practice and was not necessarily related to patients’ inability to complete device pairing or transmit data independently.

**Table 2.** Connectivity adherence: Percentage of patients able to connect to the app and to send a transmission.

|  | App |
|---|---|
| Patients able to pair device and RM App | 257 (100%) |
| Patients able to pair device and RM App by themselves | 206 (80%) |
| Patients who did not perform the pairing by themselves:<br>Reasons/Solutions<br>Caregiver/relative performed it<br>Patient non accustomed to technology<br>Hospital staff performed it<br>Connection issues<br>SyncUp team supported the patient | 2 (4%)<br>26 (51%)<br>21 (41%)<br>2 (4%)<br>0 (0%) |
| Patients able to send the first RM transmission | 257 (100%) |
| Patients able to send the first RM transmission by themselves | 217 (84%) |
| Patients who did not perform the first transmission by themselves<br>Reasons/Solutions<br>Caregiver/relative performed it<br>Patients not accustomed to technology<br>Hospital staff performed it<br>Connection issues<br>SyncUp team supported the patient | 1 (2.5%)<br>22 (55%)<br>16 (40%)<br>1 (2.5%) |

### Acceptance and satisfaction on descriptive objective

In Figure 2, the median of the five-point scale mean scores is reported as grouped in the five areasof patient acceptance and satisfaction based on the applicability of the items at different stages of the study (baseline or follow-up). The comparison between baseline and follow-up status is shown in Table 5 . The total of 137 REMASQ questionnaires were collected at baseline and 62 (24% (CI:19.1%-29.8%)) at 6-month follow-up. The mean scores for each of the 12 REMASQ items are presented in Tables 3, 4, and 5 and visualized in figure 2,3 and4, rispectively. Applying the predefined criteria for positive responses (score ≥2 for positively worded items and score <2 for the two negatively worded items), overall patient satisfaction with the remote monitoring system was 100%

**Figure 2.**
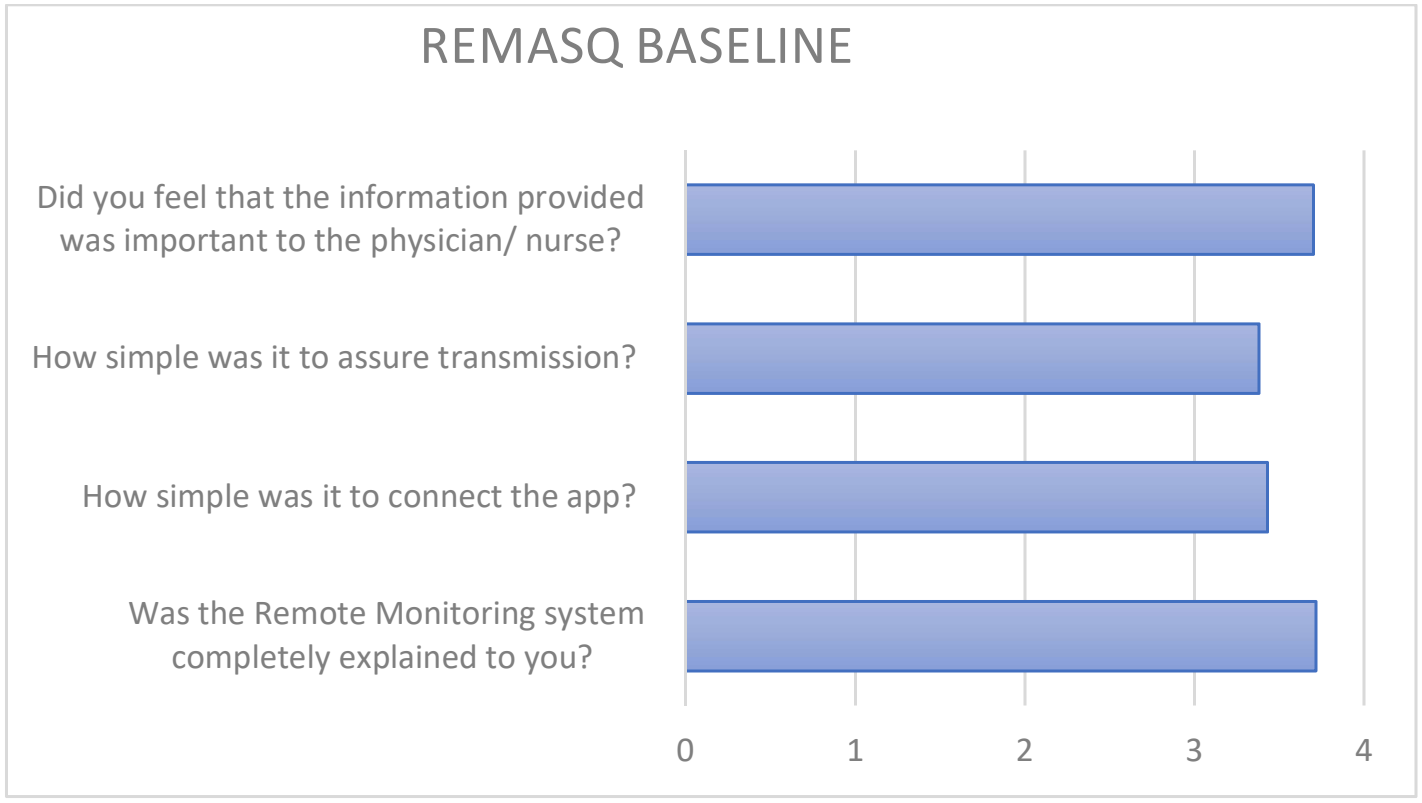
Baseline patient acceptance of smartphone-based remote monitoring. Mean scores for REMASQ questionnaire items assessed at baseline (n = 137). Scores are reported on a 0-4 Likert scale, with higher scores indicating greater acceptance and perceived usefulness of smartphone-based remote monitoring.

**Figure 3.**
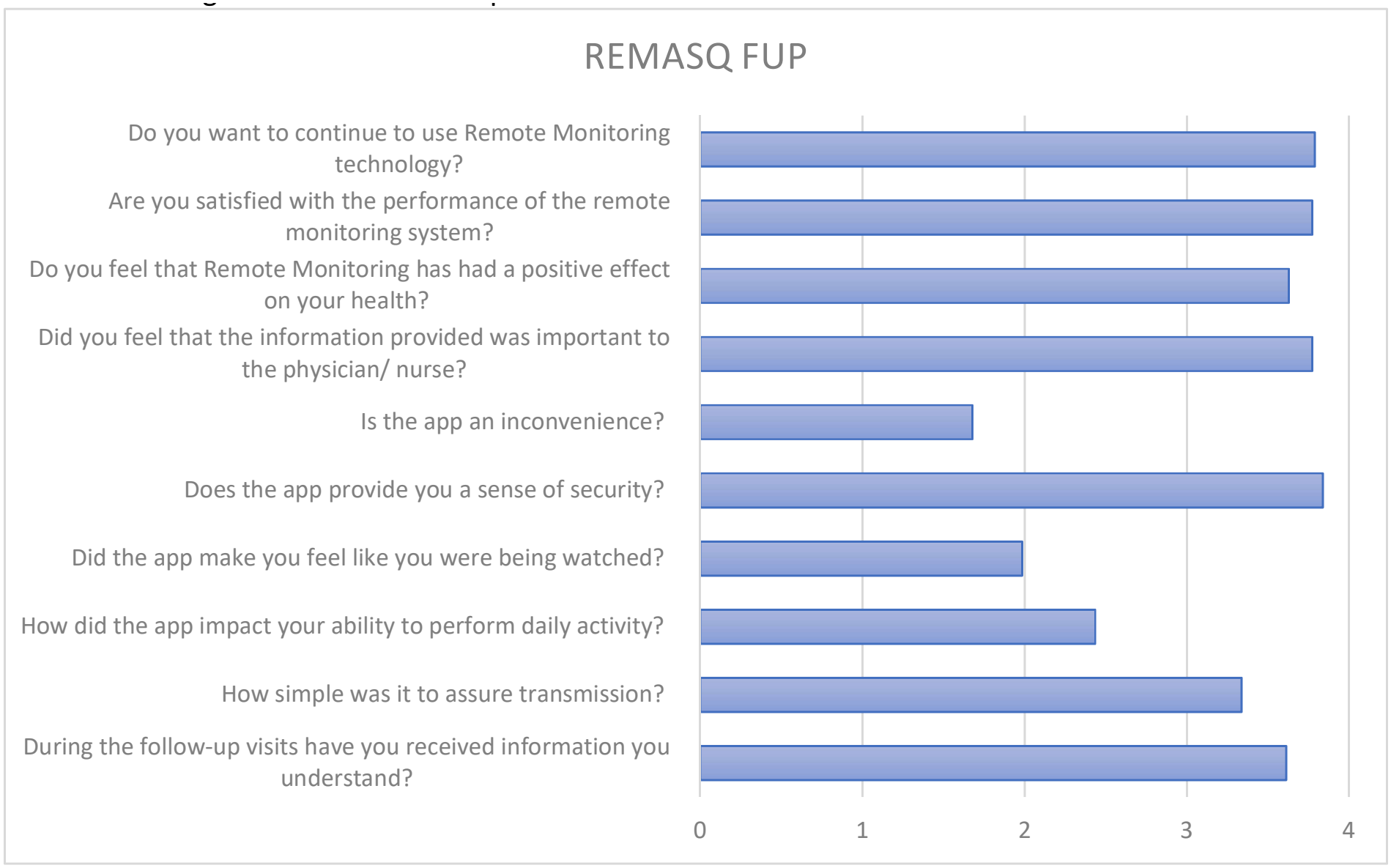
Patient-reported acceptance of smartphone-based remote monitoring at 6-month follow-up. Distribution of responses to the 12 REMASQ questionnaire items among patients who completed the 6-month assessment (n = 62). Responses are reported on a five-point Likert scale (0-4), with higher scores indicating greater acceptance and satisfaction with smartphone-based remote monitoring. For the item assessing perceived inconvenience and being watchd, the score interpretation was reversed, with lower scores indicating a more favorable response.

**Figure 4.**
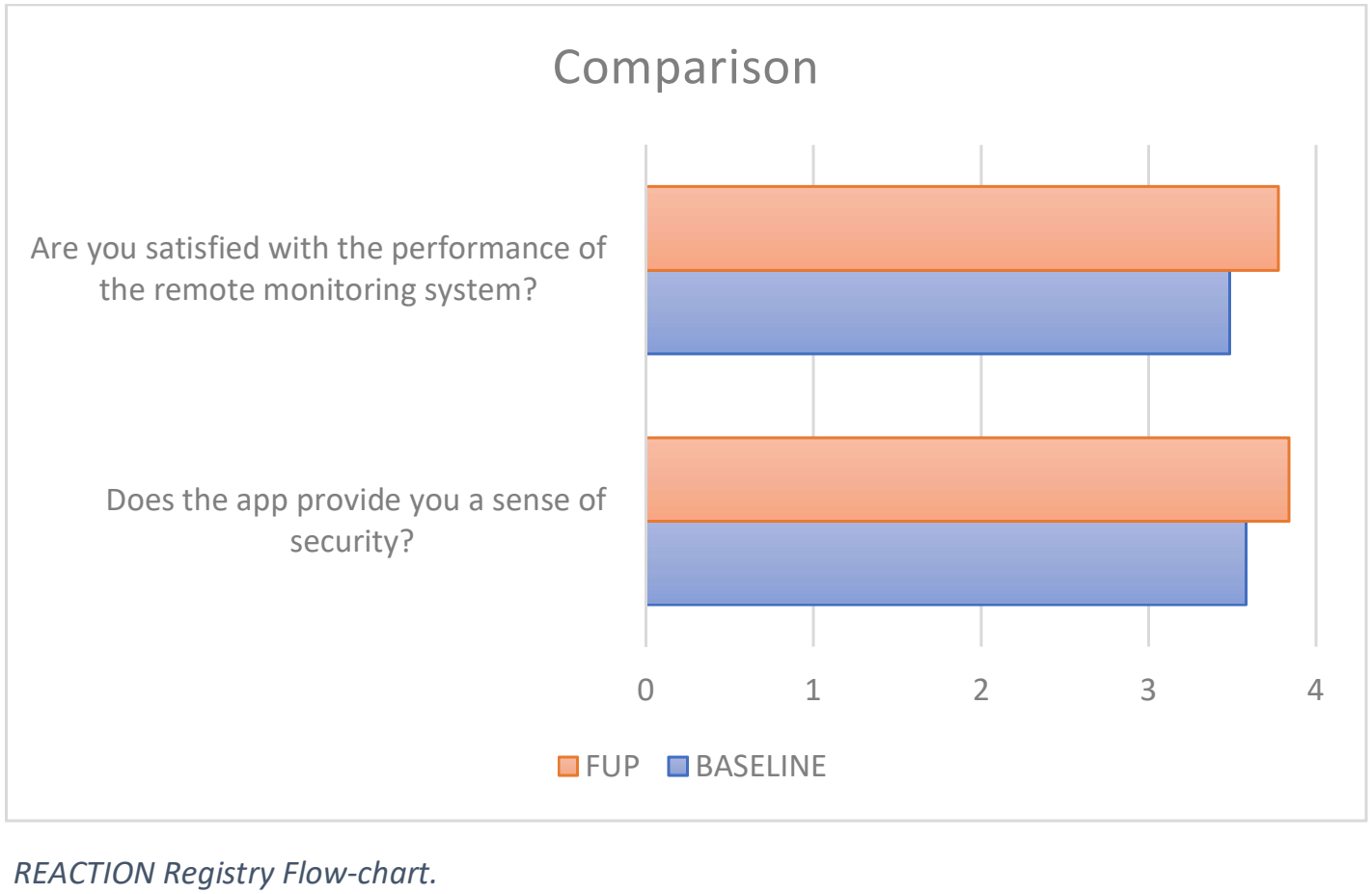
Comparison of REMASQ scores between baseline and 6-month follow-up among patients who completed the questionnaire at follow-up. Data are presented as mean ± standard deviation.

**Table 3.** Mean (± SD) REMASQ scores at baseline (n = 137). Items applicable only at baseline.

|  |  |
|---|---|
| Did you feel that the information provided was important to the physician/ nurse? | 3.70 ± 0.64 |
| How simple was it to assure transmission? | 3.38±0.97 |
| How simple was it to connect the app? | 3.43±0.94 |
| Was the Remote Monitoring system completely explained to you? | 3.71±0.64 |

**Table 4.** Mean (± SD) REMASQ scores at 6-month follow-up (n = 62).

|  |  |
|---|---|
| Do you want to continue to use Remote Monitoring technology? | 3.79±0.48 |
| Are you satisfied with the performance of the remote monitoring system? | 3.77±0.49 |
| Do you feel that Remote Monitoring has had a positive effect on your health? | 3.62±0.77 |
| Did you feel that the information provided was important to the physician/ nurse? | 3.77±0.56 |
| Is the app an inconvenience? | 1.68±1.92 |
| Does the app provide you a sense of security? | 3.83±0.37 |
| Did the app make you feel like you were being watched? | 1.98±1.83 |
| How did the app impact your ability to perform daily activity? | 2.43±1.67 |
| How simple was it to assure transmission? | 3.34±1.11 |
| During the follow-up visits have you received information you understand? | 3.61±0.64 |

**Table 5.** REMASQ items showing significant change between the 62 patients which had the comparison fup at 6 month.

|  | BASELINE | FUP | P |
|---|---|---|---|
| Does the app provide you a sense of security? | 3.58±0.78 | 3.83±0.37 | 0.020 |
| Are you satisfied with the performance of the remote monitoring system? | 3.48±0.78 | 3.77±0.49 | 0.014 |

## DISCUSSION

Remote monitoring is becoming the standard strategy for the follow-up of patients who receive cardiac implantable electronic devices (CIEDs) and is currently recommended by international professional practice guidelines [10]. Large randomized clinical trials have demonstrated the added value of remote monitoring in the clinical management of patients with CIEDs [11]. Moreover, remote monitoring significantly shortens the reaction time to detected clinical or device-related events [12]. Early responses to device malfunctions or adverse clinical events may have a substantial impact on patient outcomes [12–15].

From this perspective, remote monitoring is designed to enable early clinical interventions in response to daily alerts, tailored to individual patient and device characteristics. In addition, Bluetooth technology, by enabling timely patient-initiated transmissions, may further enhance these benefits. The remote monitoring website also serves as a virtual, easily accessible data repository, allowing physicians to review device diagnostic information and promptly act in the event of alerts related to patient- or device-related malfunctions.

Tilz et al. demonstrated excellent patient compliance with a smartphone-based remote monitoring paradigm enabled by implantable cardiac monitors, supporting the suitability of this technology for future generations of cardiac implantable devices [8]. Similar findings were reported by Tarakji et al., who showed that Bluetooth-enabled pacemakers combined with a remote monitoring application significantly outperformed traditional bedside console-based remote monitoring systems, improving both transmission success rates and patient experience [17]. Direct comparisons with previous studies should be interpreted cautiously, as the REACTION registry assessed successful initial pairing and transmission, whereas most previous studies evaluated long-term transmission adherence. Our findings demonstrate high rates of successful onboarding and initial connectivity in routine clinical practice.In fact, 100% of the 257 patients enrolled in the REACTION Registry were successfully connected to the application and were able to transmit data. Tarakji et al. [17] reported that an app-based system achieved a 94.6% success rate for scheduled remote monitoring transmissions, comparable to the results reported by Tilz et al. [8].

REACTION assessed initial onboarding success and early connectivity; previous studies evaluated long-term transmission performance and direct comparison between these endpoints should be interpreted with attention.

Unfortunately, longitudinal connectivity metrics such as connectivity gaps, median disconnected days, and percentage of scheduled transmissions successfully completed were not prespecified and were not systematically collected within the registry database.

An exploratory comparison between patients who completed pairing independently and those who received assistance did not reveal substantial differences in age, sex, or smartphone platform. A slightly higher proportion of assisted patients used a company-provided smartphone. These findings suggest that the provision of assistance was more likely related to local onboarding practices than to specific patient characteristics.

Our study also showed 100% acceptance and satisfaction rate with Bluetooth-based remote monitoring, exceeding the levels reported in previous studies. Ricci et al. [9], using the same questionnaire, reported a mean percentage of favorable responses of 96.3 ± 18.8% (95% CI: 95.2– 97.2%). Tarakji et al. [17] showed that among patients with both compatible smart devices and implanted cardiac devices, 92% were willing to adopt remote monitoring, and 87% of these were willing to use a mobile application as their monitoring platform.

An additional finding from our data is that European patients received structured assistance for pairing and transmission activities from hospital staff and dedicated technical support teams as part of routine clinical practice at the participating sites. Importantly, the support provided by participating centers reflected routine clinical practice and should not be interpreted as evidence that patients were unable to complete pairing or transmission independently. Following the initial onboarding process, most patients continued to use the system autonomously.

### Clinical implications

The REACTION Registry provides evidence on the feasibility, ease of use and patient acceptance of Bluetooth-enabled patient-facing mobile applications which can improve efficacy, efficiency and patient adherence of remote monitoring) in CIED patients.

In this new era, in which individuals are increasingly connected and willing to share health-related information, this study confirms that patients can become active participants in the communication of their own health data and in their interaction with clinicians, ultimately contributing to improvements in health outcomes. Once integrated into patients’ daily lives, smartphone applications may pave the way for a bidirectional flow of information in future generations, as well as for enhancing adherence to prescribed therapies and lifestyle recommendations.

## LIMITATIONS

This study has several limitations that should be acknowledged. The main limitation of the REACTION Registry is the inability to enroll patients in the bedside transmitter group, due to the rapid replacement of this technology during the study period. Consequently, a direct comparison between the two monitoring methodologies was not feasible. Nevertheless, the study successfully met its primary endpoint, demonstrating satisfactory levels of patient adherence and acceptance.

Then, although a 12-month follow-up was planned in the study protocol, these data were not collected, limiting the assessment of longer-term outcomes.. Therefore, our findings should be interpreted as reflecting the initial implementation phase of this monitoring approachPatients were enrolled consecutively but unfortunately, a formal screening log was not prospectively collected and therefore the total number of screened but non-enrolled patients cannot be reliably reconstructed. Furthermore, the REMASQ response rate was relatively low, with 137/257 participants (∼53%) completing the questionnaire at baseline and 62/257 (∼24%) at 6 months. This may introduce selection bias, as respondents were likely to be more engaged with the technology and potentially more satisfied than non-respondents, thereby overestimating patient-reported outcomes. Finally, the study was conducted using a single-vendor device system, which may limit the generalizability of the findings to other Bluetooth-enabled CIED platforms and reduce external validity. These findings should be interpreted within the context of a selected population using a single manufacturer’s remote monitoring system and receiving routine onboarding support from participating centers.

## CONCLUSION

The results of the REACTION registry provides relevant information about adherence and effectiveness of the Bluetooth technology and smartphone applications in a patient population wearing CIEDs. These study results may further improve organization and delivery of RM with possible benefit on patient care and healthcare resources utilization.

## Data Availability

The data that support the findings of this study are available from the corresponding author upon reasonable request.

## ACKNOWLEDGMENTS

The authors gratefully acknowledge all investigators and study staff at the participating centers for their invaluable contribution to patient recruitment, follow-up, data collection, and study conduct.

